# Effect of Age at Type 1 Diabetes Diagnosis on Prospective Risk for First-Degree Relatives

**DOI:** 10.64898/2026.12.21.26369431

**Authors:** Gregory L Power, Michael J Tansey, Joseph B Lang, Catherina T Pinnaro, Andrew W Norris

## Abstract

**Objectives:** This study investigated whether the age at type 1 diabetes diagnosis of a proband affects the prospective risk of developing type 1 diabetes for their first-degree relatives and whether the age at diagnosis of a proband is correlated with the age of diabetes diagnosis of their relatives.

**Research Design and Methods:** Cohort data for 125,919 individuals with a first-degree relative with type 1 diabetes was obtained from the TrialNet Pathway to Prevention Study. The data were used to develop multivariate logistic regression models, calculate risk ratios, calculate Pearson correlations, and complete survivorship analysis.

**Results:** Within the TrialNet population, multivariate logistic regression modelling found decreasing odds of developing type 1 diabetes for each additional year of age at proband diagnosis among identical twins (odds ratio (OR) [95%CI] = 0.90 [0.84-0.95], *n= 522*), children (OR [95%CI] = 0.98 [0.97-0.98], *n=* 40,089), and siblings (OR [95%CI] =0.94 [0.93-0.95], *n=* 75,374). There were significant correlations between ages of diagnosis for identical twins (R = 0.85, p < 0.01, n = 61), non-identical twins (R = 0.9, p < 0.01, n = 36), siblings (R = 0.39, p < 0.01) and children (R= 0.47, p < 0.01) of individuals with type 1 diabetes.

**Conclusions:** Type 1 diabetes onset earlier during childhood is associated with increased prospective risk to family members. This has potential implications for family screening, research study design, and risk counseling.

**Twitter Summary:** A younger age at type 1 diabetes diagnosis raises risk for first-degree relatives to subsequently develop type 1 diabetes, with a stronger effect for siblings than for children of individuals with type 1 diabetes.

**Article Highlights:**

- Why did we undertake this study? Risk stratification for development of type 1 diabetes can help guide screening recommendations and family conversations.
- What is the specific question(s) we wanted to answer? Does an individual’s age at diagnosis affect the risk for their first-degree relatives to develop type 1 diabetes? Relatedly, are ages at diagnoses among family members correlated?
- What did we find? First-degree relatives of individuals diagnosed at younger ages had higher risk for development of type 1 diabetes. There is a significant correlation between ages of diagnosis for first-degree relatives.
- What are the implications of our findings? Research, screening and risk counseling should consider that relatives of children diagnosed with type 1 diabetes at a young age are at increased risk.

---

Individuals with a family history of type 1 diabetes are at a significantly higher risk of developing type 1 diabetes themselves compared to individuals without a family history of type 1 diabetes [1–4]. For siblings of individuals with type 1 diabetes, the estimated lifetime prevalence is 6-7%, compared to 0.4% for the general population in the United States [3, 4]. For children of individuals with type 1 diabetes, the estimated lifetime prevalence ranges from 1.3-5% and 6-9% for female and male parents respectively [4].

Although this increased risk for relatives is well established [1–4], it is less clear whether the age at which the family member (i.e. proband) was diagnosed with type 1 diabetes is predictive of subsequent risk for first-degree relatives to develop type 1 diabetes. It is also uncertain whether the age at which a family member is diagnosed with type 1 diabetes is correlated with the age of diagnosis in their proband relative.

For monozygotic twins, there is a strong correlation between ages of diagnosis of type 1 diabetes, and a significant increase in risk for the co-twin to develop type 1 diabetes when one monozygotic twin is diagnosed at a younger age [5, 6]. For (non-twin) siblings, the impact of young age of proband diagnosis is less clear, with some studies finding a greater risk to develop type 1 diabetes [7, 8], but other studies finding no difference in risk [9]. Parent-child studies are limited, although some suggest an increased risk when the father, although not the mother, is diagnosed at a young age [10]. Studies have shown modest correlation in age of onset between siblings [9, 11], although they have not found correlations among parent-child pairs [11]. Although there have been studies that have included autoantibodies [6], these have not been widely included in studies investigating familial age of onset effects [5, 7–11].

Type 1 Diabetes TrialNet (TrialNet) is an international network of researchers that conducts human studies to delay, prevent, and reverse the progression of type 1 diabetes [12–14]. TrialNet has multiple studies, including the Pathway to Prevention study (TN01) [12, 13]. Individuals can qualify for this study if they are between the ages of 2 and 45 years old and have a first-degree relative with type 1 diabetes [14]. At enrollment, detailed family history, including age of diagnosis in the proband is collected [14]. These individuals are subsequently screened for diabetes-related autoantibodies. Individuals with at least one positive autoantibody are followed longitudinally to monitor for development of type 1 diabetes [13, 14]. This permits the ascertainment of type 1 diabetes diagnosis date of the relative(s) [14].

The primary aim of this study was to analyze longitudinal data from TN01 to investigate whether the age at type 1 diabetes diagnosis of a proband affects the risk of developing positive antibodies or clinical type 1 diabetes for their first-degree relatives. The secondary aim of this study was to determine if the age at diagnosis of a proband is correlated with the age of diabetes diagnosis of their relatives. We hypothesize individuals with a first-degree relative diagnosed with type 1 diabetes at a younger age have an increased risk of developing type 1 diabetes compared to individuals with a first-degree relative diagnosed with type 1 diabetes at an older age. Additionally, we hypothesize there is a positive correlation between age of diagnoses of type 1 diabetes among first-degree relatives.

## Research Design and Methods

This study analyzed anonymized cohort data obtained from the TrialNet Pathway to Prevention Study (NCT00097292). Our analysis was determined to be non-human subjects research from the University of Iowa and was exempted from further review by the University of Iowa Institutional Review Board. Data from the TrialNet Pathway to Prevention Study was obtained from TrialNet’s Publication Committee. 126,629 individuals with data collected between March 14, 2004, and July 31, 2025, were considered for inclusion in the study.

### Inclusion and exclusion criteria

Inclusion and exclusion criteria for TN01 are outlined in the study protocol [5]. For our study, inclusion criteria for participants also included a known age at time of diagnosis in the proband with type 1 diabetes. Participants also needed at least one set of autoantibodies obtained either by age 18 or by the age of diagnosis in the proband if the proband was diagnosed after age 18. Given that very few individuals with a proband child with type 1 diabetes were screened by age 18, all individuals with only a child proband with type 1 diabetes were excluded. Data with obvious entry errors, such as relative diagnosis after 100 years of age, were also excluded from the study. After applying above criteria, 125,919 out of 126,629 individuals (99.4% of considered population) qualified for inclusion in the study.

### Data analyzed

Data included for analysis for the proband included relative type, sex, and age at diagnosis. Data included for the screened individuals included sex, race and ethnicity, age at initial and subsequent screenings, antibody results from all screenings, participation in any TrialNet interventional trials, and age at date of type 1 diabetes diagnosis when applicable. Up to five autoantibodies were measured for individuals, including GAD65, ICA, mIAA, IA2, and ZnT8.

### Statistical analysis

Statistical analyses were performed using R version 4.4.2 (R Core Team (2024). R: A Language and Environment for Statistical Computing. R Foundation for Statistical Computing, Vienna, Austria. <https://www.R-project.org/>.) R packages utilized for completion of analysis included base, tidyverse, survival, survminer, ggpubr, broom and emmeans.

### Logistic Regression Modeling

Multivariate logistic regression was used to assess for association between proband age at diagnosis and risk of type 1 diabetes by relative type. The model developed included age of diagnosis in the proband and specific relative type, as well as their interaction. Based on prior evidence demonstrating higher risk among offspring of fathers with type 1 diabetes compared to mothers with type 1 diabetes [1, 4, 10], sex of the proband, as well as sex of screened individuals were included as covariates.

Individuals with multiple first-degree relatives with type 1 diabetes were modeled as a separate category. Model based estimates of the relationship between proband age at diagnosis and risk of type 1 diabetes in the screened individual were subsequently plotted alongside observed percentage of development of type 1 diabetes for each proband age within the TrialNet population, stratified by relative type.

### Relative Risk Analysis

Individuals were divided into four groups based upon the age of diagnosis of type 1 diabetes in the proband (≤ 5 years, 6-10 years, 11-18 years, > 18 years). These age groups were defined *a priori* based on cutoffs used in prior studies [6–8]. Individuals with multiple first-degree relatives with type 1 diabetes were included based on the youngest age of proband diagnosis, with number of first-degree relatives with type 1 diabetes noted. Outcomes assessed included percentages of individuals who developed two or more positive antibodies, who developed type 1 diabetes, or who developed type 1 diabetes by age 10. The cutoff for diagnosis by age 10 was chosen to assess for development of type 1 diabetes at a young age, as well as for comparison with previous studies [7]. These percentages were calculated within each first-degree relative type by age group. Children were calculated as a whole group, with subgroup analysis completed based on whether their mother or father was the proband. Risk ratios for first-degree relatives for the three proband age categories over age 5 were calculated relative to those whose proband was diagnosed at less than or equal to 5 years. This was calculated separately for each relative type for each of the three outcomes.

Statistical significance was determined using chi-square analysis without Yates correction, with p-values adjusted using the Holm-Bonferroni method to minimize the family-wise error rate. Null hypotheses were rejected if the adjusted p-values were below the 0.05 threshold.

### Age Correlation Analysis

The 2228 individuals screened by TrialNet (1.77% of analyzed population) who subsequently developed type 1 diabetes were included in this analysis. Individuals were divided by type of first-degree relative with type 1 diabetes; the 240 individuals with multiple first-degree relatives with type 1 diabetes were analyzed as a separate group from the 1988 individuals with a single first-degree relative with type 1 diabetes.

Pearson correlations were calculated to assess the strength of the relationship between age at diagnosis in the proband and age at diagnosis in the screened relative for each relative subtype. A linear regression model was used to determine the effect of each additional year at time of proband diagnosis on predicted age at diagnosis of type 1 diabetes in the screened relative and was subsequently plotted for each relative type. For individuals with multiple first-degree relatives with type 1 diabetes, this analysis was completed through use of youngest proband diagnosis age.

### Survivorship Analysis

Cox proportional hazards regression compared individuals divided into four groups based upon the age of diagnosis of type 1 diabetes in the proband (≤ 5 years, 6-10 years, 11-18 years, > 18 years). Analysis was completed for each relative type.

Individuals with multiple first-degree relatives with type 1 diabetes were included based on the youngest age of proband diagnosis. Individuals without a diagnosis of type 1 diabetes were considered to be diabetes free through last date of data collection (July 31, 2025).

## Results

### Baseline characteristics

Characteristics for the 125,919 screened individuals included in this study are shown for the total population, as well as for each proband diagnosis age group (Table 1). The median (IQR) age at which individuals were initially screened for pancreatic autoantibodies was 9 (5-13) years. The median (IQR) age at which the proband was initially diagnosed with type 1 diabetes was 10 (6-15). Screened relatives were 50.8% female, while probands were 49.1% female.

**Table 1.**
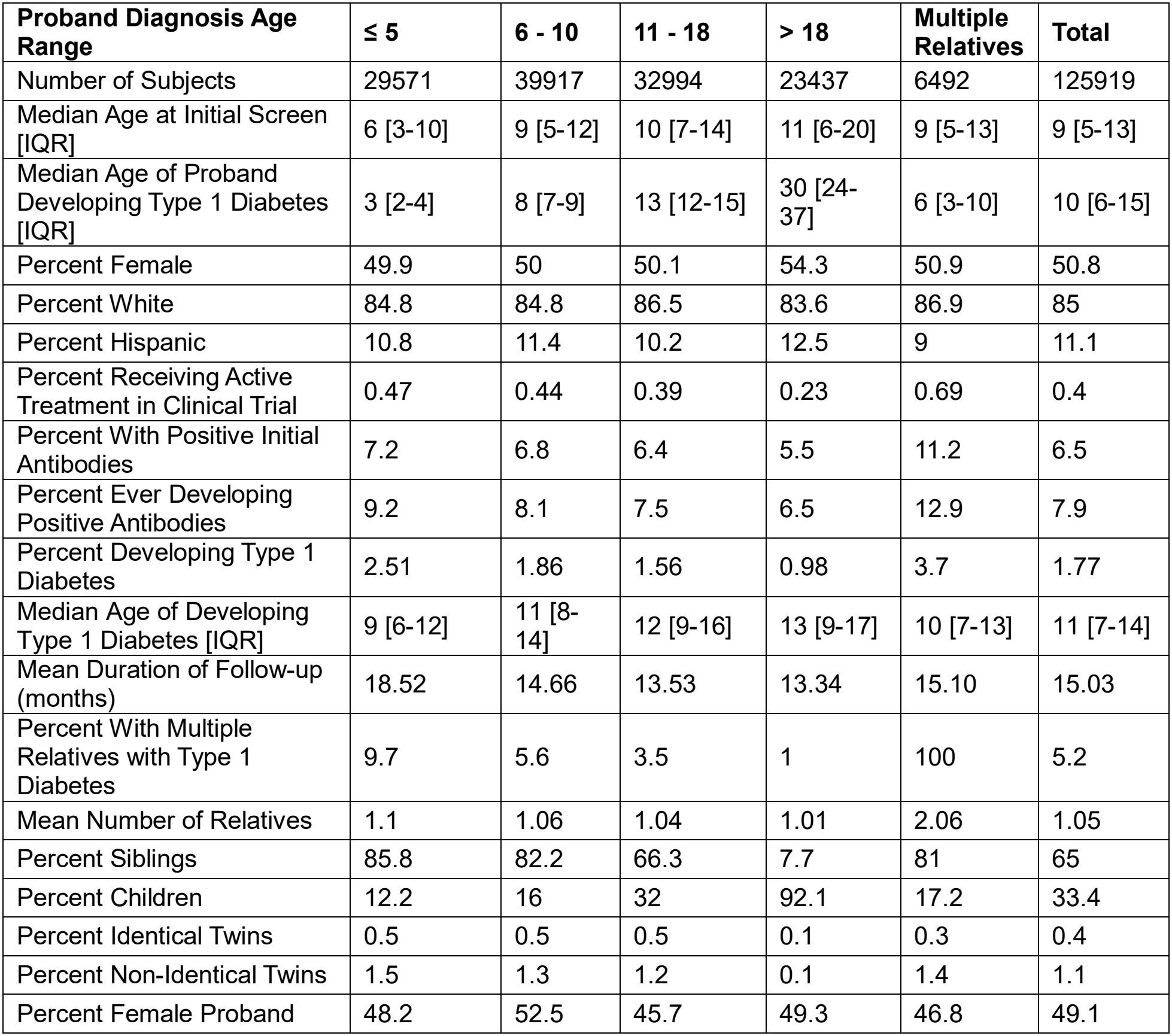
Baseline demographic and clinical characteristics stratified by proband age at diagnosis. For individuals with multiple relatives, the youngest diagnosed proband is utilized.

| **Proband Diagnosis Age Range** | **≤ 5** | **6 - 10** | **11 - 18** | **> 18** | **Multiple Relatives** | **Total** |
|---|---|---|---|---|---|---|
| Number of Subjects | 29571 | 39917 | 32994 | 23437 | 6492 | 125919 |
| Median Age at Initial Screen [IQR] | 6 [3-10] | 9 [5-12] | 10 [7-14] | 11 [6-20] | 9 [5-13] | 9 [5-13] |
| Median Age of Proband Developing Type 1 Diabetes [IQR] | 3 [2-4] | 8 [7-9] | 13 [12-15] | 30 [24-37] | 6 [3-10] | 10 [6-15] |
| Percent Female | 49.9 | 50 | 50.1 | 54.3 | 50.9 | 50.8 |
| Percent White | 84.8 | 84.8 | 86.5 | 83.6 | 86.9 | 85 |
| Percent Hispanic | 10.8 | 11.4 | 10.2 | 12.5 | 9 | 11.1 |
| Percent Receiving Active Treatment in Clinical Trial | 0.47 | 0.44 | 0.39 | 0.23 | 0.69 | 0.4 |
| Percent With Positive Initial Antibodies | 7.2 | 6.8 | 6.4 | 5.5 | 11.2 | 6.5 |
| Percent Ever Developing Positive Antibodies | 9.2 | 8.1 | 7.5 | 6.5 | 12.9 | 7.9 |
| Percent Developing Type 1 Diabetes | 2.51 | 1.86 | 1.56 | 0.98 | 3.7 | 1.77 |
| Median Age of Developing Type 1 Diabetes [IQR] | 9 [6-12] | 11 [8-14] | 12 [9-16] | 13 [9-17] | 10 [7-13] | 11 [7-14] |
| Mean Duration of Follow-up (months) | 18.52 | 14.66 | 13.53 | 13.34 | 15.10 | 15.03 |
| Percent With Multiple Relatives with Type 1 Diabetes | 9.7 | 5.6 | 3.5 | 1 | 100 | 5.2 |
| Mean Number of Relatives | 1.1 | 1.06 | 1.04 | 1.01 | 2.06 | 1.05 |
| Percent Siblings | 85.8 | 82.2 | 66.3 | 7.7 | 81 | 65 |
| Percent Children | 12.2 | 16 | 32 | 92.1 | 17.2 | 33.4 |
| Percent Identical Twins | 0.5 | 0.5 | 0.5 | 0.1 | 0.3 | 0.4 |
| Percent Non-Identical Twins | 1.5 | 1.3 | 1.2 | 0.1 | 1.4 | 1.1 |
| Percent Female Proband | 48.2 | 52.5 | 45.7 | 49.3 | 46.8 | 49.1 |

The median age at initial screen was significantly different between age groups (p < 0.001), with relatives of probands diagnosed by age 5 being screened at the youngest age. Additionally, there were significantly more individuals with multiple relatives among those with probands diagnosed by age 5 (p < 0.001).

To account for the younger screened population and increased number of individuals with multiple relatives among individuals with their proband relative diagnosed by age 5, subgroup analysis was completed among individuals initially screened before age 6 that only had a single relative with type 1 diabetes (Table 2). Within this subgroup, the median (IQR) age at initial screening was 3 (2-4) for each age group, except for between ages 6 and 10, which was 3 (2-5). Within this subgroup, individuals continued to have higher rates of ever developing antibodies or developing type 1 diabetes when the proband was diagnosed by age 5 (9.70%, 2.94%) compared to when the proband was diagnosed between ages 6 and 10 (7.60%, 1.80%), between ages 11 and 18 (7.20%, 1.83%), or after age 18 (6.10%, 1.01%).

**Table 2.** Baseline demographic and clinical characteristics stratified by proband age at diagnosis among individuals initially screened before age 6 with only a single relative with type 1 diabetes.

| **Proband Diagnosis Age Range** | **≤ 5** | **6 - 10** | **11 - 18** | **> 18** | **Total** |
|---|---|---|---|---|---|
| Number of Subjects | 11556 | 10232 | 6407 | 5726 | 33921 |
| Median Age at Initial Screen [IQR] | 3 [2-4] | 3 [2-5] | 3 [2-4] | 3 [2-4] | 3 [2-4] |
| Median Age of Proband Developing Type 1 Diabetes [IQR] | 3 [2-4] | 8 [7-9] | 13 [12-15] | 26 [22-31] | 8 [4-13] |
| Percent Female | 49.8 | 49 | 50 | 47.7 | 49.2 |
| Percent White | 85.4 | 84.3 | 87.9 | 88.1 | 86 |
| Percent Hispanic | 10.3 | 11.5 | 10.1 | 7.4 | 10.1 |
| Percent Receiving Active Treatment | 0.51 | 0.49 | 0.42 | 0.42 | 0.47 |
| Percent With Positive Initial Antibodies | 6.8 | 5.5 | 5.1 | 3.9 | 5.6 |
| Percent Ever Developing Positive Antibodies | 9.7 | 7.6 | 7.2 | 6.1 | 8 |
| Percent Developing Type 1 Diabetes | 2.94 | 1.8 | 1.83 | 1.01 | 2.06 |
| Median Age of Developing Diabetes [IQR] | 6 [4-9] | 7 [5-10] | 7 [5-9] | 6.5 [5-11] | 7 [4-10] |
| Mean Duration of Follow-up (months) | 24.25 | 20.65 | 23.44 | 26.17 | 23.33 |
| Percent Siblings | 81.1 | 69.6 | 25.4 | 0.3 | 53.5 |
| Percent Children | 16 | 30.3 | 74.5 | 99.7 | 45.5 |
| Percent Identical Twins | 0.9 | 0 | 0 | 0 | 0.3 |
| Percent Non-Identical Twins | 2 | 0.1 | 0 | 0 | 0.7 |
| Percent Female Proband | 49.2 | 53.7 | 51.2 | 47.8 | 50.7 |

The effectiveness of antibody screening to ascertain risk was assessed. Out of the 125,919 individuals included in this analysis, 117,690 individuals (93.5%) initially screened negative for antibodies. Out of those, 81,023 individuals (68.8%) did not receive any additional screening, while 36,667 individuals (31.2%) were screened at least one additional time. Of the individuals who received a single screening, 108 individuals (0.13%) subsequently reported development of type 1 diabetes to TrialNet.

Among these, type 1 diabetes diagnosis was reported to TrialNet between 7 and 3988 days (median = 537 days) after the initial negative screen. Of the individuals who initially screened negative but received any additional screening, 283 individuals (0.77%) subsequently reported development of type 1 diabetes to TrialNet, including 46 individuals (0.13%) who had multiple negative screens.

### Logistic odds by proband age at diagnosis

Logistic regression modelling found that the odds of developing type 1 diabetes decreased with each additional year of age at diagnosis of the proband. This effect was observed among identical twins (odds ratio (OR) [95%CI] = 0.90 [0.84-0.95], *n= 522*), children (OR [95%CI] = 0.98 [0.97-0.98], *n=* 40,089), and siblings (OR [95%CI] =0.94 [0.93-0.95], *n=* 75,374). No significant association was observed for non-identical twins (OR [95% CI] = 0.98 [0.91 – 1.06], n = 1254). Among individuals with multiple first-degree relatives with type 1 diabetes, the odds of developing type 1 diabetes similarly decreased with each additional year of age of diagnosis of the youngest affected relative (OR [95% CI] = 0.94 [0.93 - 0.95], n = 6402). A graphical representation of predicted probability to develop type 1 diabetes based on age of diagnosis in the proband, alongside observed percentage of development of type 1 diabetes for each proband age, is shown for each relationship type (Figure 1).

**Figure 1:**
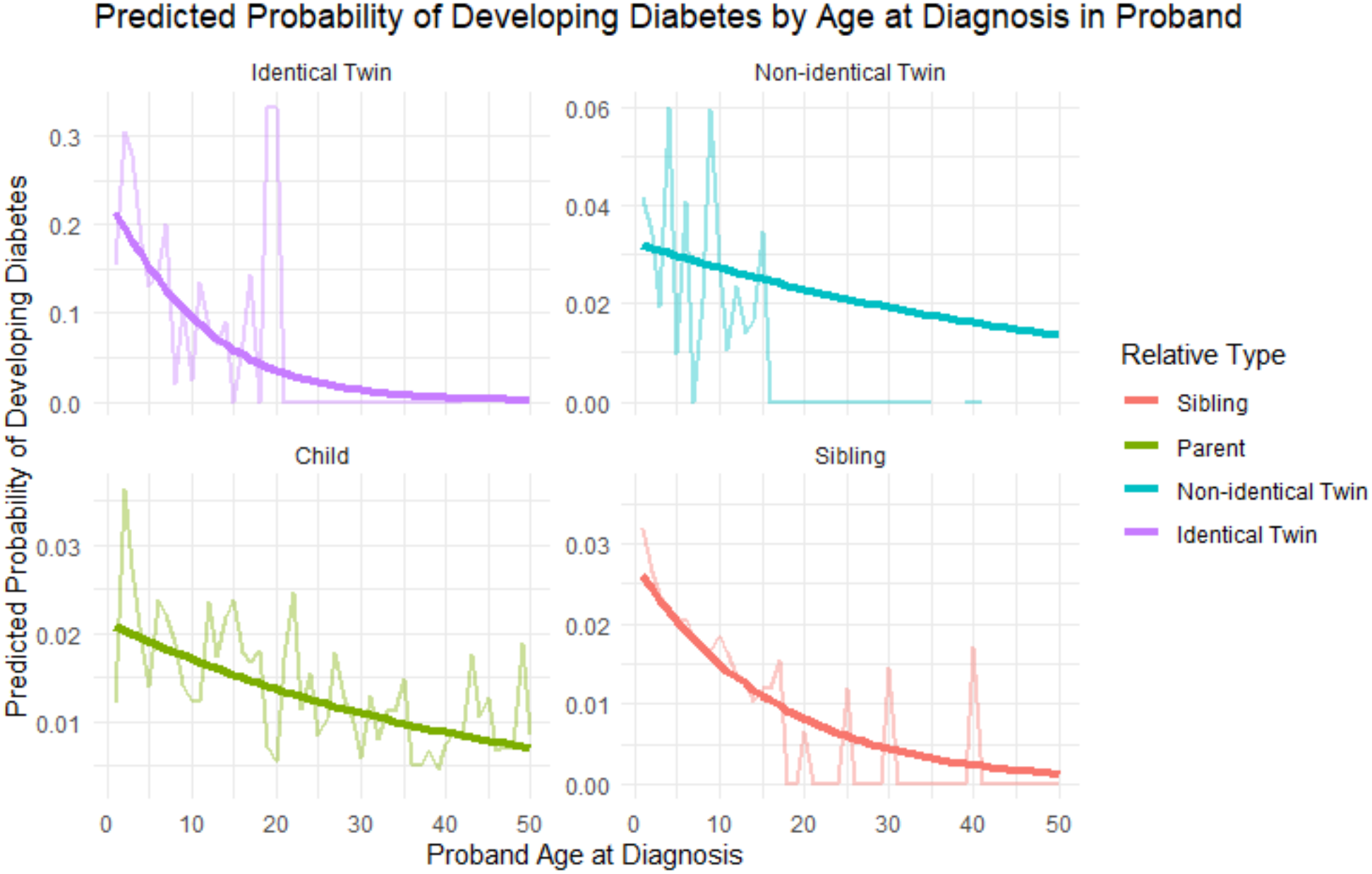
Bold lines - predicted probability for individuals to develop type 1 diabetes by proband age of diagnosis, calculated from logistic regression by relative type. Muted lines – observed percentage developing type 1 diabetes by proband age.

### Risk ratios by proband age at diagnosis

Siblings of probands diagnosed by age 5 showed statistically significantly increased risk for all three outcomes assessed compared to siblings of probands diagnosed between ages 6 and 10, between ages 11 and 18, or after age 18 (Table 3).

**Table 3:** Risk ratios for individuals to develop two or more antibodies, to develop type 1 diabetes, or to develop type 1 diabetes by age 10, comparing if the proband was diagnosed by age 5 versus other age ranges. Adjusted p-values via Holm-Bonferroni method are shown. Using level of significance of p = 0.05, significant results are shown in bold. ^a^ 0 out of 1798 siblings of probands diagnosed after age 18 were diagnosed by age 10. ^b^ Outcome unobtainable for probands not diagnosed by age 10.

|  |  | Development of Two or More Antibodies |  | Development of Type 1 Diabetes |  | Development of Type 1 Diabetes by Age 10 |  |
| Relative | Age Comparison | RR [95% CI] | p-value | RR [95% CI] | p-value | RR [95% CI] | p-value |
|---|---|---|---|---|---|---|---|
| Sibling | ≤ 5 vs 6 - 10 | **1.15 [1.07-1.23]** | **0.001** | **1.34 [1.2-1.5]** | **< 0.001** | **2.15 [1.81-2.56]** | **< 0.001** |
|  | ≤ 5 vs 11 - 18 | **1.34 [1.24-1.46]** | **< 0.001** | **1.81 [1.58-2.08]** | **< 0.001** | **4.78 [3.64-6.28]** | **< 0.001** |
|  | ≤ 5 vs > 18 | **2.05 [1.55-2.71]** | **< 0.001** | **10.98 [4.11-29.33]** | **< 0.001** | N/A<sup>a</sup> |  |
| Child of Parent with T1D | ≤ 5 vs 6 - 10 | 1.25 [1.04-1.51] | 0.105 | 1.23 [0.92-1.64] | 0.907 | 1.39 [0.96-2.03] | 0.087 |
|  | ≤ 5 vs 11 - 18 | 1.15 [0.97-1.36] | 0.406 | 1.13 [0.87-1.47] | 1 | **1.55 [1.09-2.19]** | **0.049** |
|  | ≤ 5 vs > 18 | **1.61 [1.37-1.88]** | **< 0.001** | **2.07 [1.6-2.68]** | **< 0.001** | **4.72 [3.24-6.88]** | **< 0.001** |
| Child of Father with T1D | ≤ 5 vs 6 - 10 | 1.21 [0.94-1.56] | 0.289 | 1.13 [0.75-1.72] | 1 | 1.5 [0.88-2.55] | 0.34 |
|  | ≤ 5 vs 11 - 18 | 1.07 [0.86-1.34] | 0.535 | 1 [0.69-1.43] | 1 | 1.52 [0.95-2.44] | 0.34 |
|  | ≤ 5 vs > 18 | **1.67 [1.35-2.07]** | **< 0.001** | **1.93 [1.35-2.76]** | **0.004** | **4.51 [2.75-7.41]** | **< 0.001** |
| Child of Mother with T1D | ≤ 5 vs 6 - 10 | 1.29 [0.99-1.7] | 0.192 | 1.3 [0.87-1.96] | 0.534 | 1.21 [0.7-2.08] | 0.49 |
|  | ≤ 5 vs 11 - 18 | 1.3 [1.01-1.68] | 0.175 | 1.35 [0.92-1.97] | 0.1335 | 1.54 [0.91-2.62] | 0.34 |
|  | ≤ 5 vs > 18 | **1.61 [1.27-2.04]** | **0.001** | **2.29 [1.57-3.34]** | **< 0.001** | **5.01 [2.78-9.04]** | **< 0.001** |
| Identical Twin | ≤ 5 vs 6 - 10 | **1.88 [1.26-2.79]** | **0.012** | **2.2 [1.28-3.78]** | **0.026** | **3.83 [1.86-7.91]** | **< 0.001** |
|  | ≤ 5 vs 11 - 18 | **2.5 [1.57-3.98]** | **< 0.001** | **2.47 [1.37-4.47]** | **0.015** | N/A<sup>b</sup> |  |
|  | ≤ 5 vs > 18 | 1.46 [0.64-3.29] | 1 | 2.4 [0.61-9.39] | 0.907 |  |  |
| Non-identical Twin | ≤ 5 vs 6 - 10 | 1.13 [0.71-1.81] | 1 | 1.02 [0.5-2.07] | 1 | 3.89 [1.08-14.03] | 0.059 |
|  | ≤ 5 vs 11 - 18 | 1.95 [1.06-3.61] | 0.142 | 1.99 [0.77-5.14] | 0.907 | N/A<sup>b</sup> |  |
|  | ≤ 5 vs > 18 | 1.29 [0.19-8.91] | 1 | 0.56 [0.08-4.06] | 1 |  |  |

Children of probands diagnosed with type 1 diabetes by age 5 showed significantly increased risk for all three outcomes only compared to children of probands diagnosed with type 1 diabetes after age 18. These differences were present for both mothers and fathers who had been diagnosed with type 1 diabetes by age 5 compared to those diagnosed after age 18. Identical twins of those diagnosed by age 5 showed significantly increased risk for all outcomes compared to identical twins of those diagnosed between 6 and 10 or between 11 and 18, but no significant differences compared to identical twins of those diagnosed after age 18. Non-identical twins did not show significant differences in risk between age groups.

### Age of diagnosis correlations

Among screened individuals who subsequently developed type 1 diabetes, there were strong correlations compared to the proband’s age of diagnosis for identical twins (R = 0.85, p < 0.01, n = 61) and non-identical twins (R = 0.9, p < 0.01, n = 36) (Figure 2). Modest, yet still significant, correlations for children (R= 0.47, p < 0.01, n = 562) and siblings (R = 0.39, p < 0.01, n = 1329) compared to probands age of diagnosis were found. For individuals with multiple relatives, there was a modest correlation (R = 0.24, p < 0.01, n = 240) of age at type 1 diabetes diagnosis compared to the youngest relative diagnosed with type 1 diabetes. Based on linear regression modeling, each one-year increase in proband age at diagnosis corresponded with a 0.99 [95% CI = 0.73 – 1.25] year increase in age at diagnosis for identical twins, a 0.91 [95% CI = 0.67 – 1.17] year increase in age at diagnosis for non-identical twins, a 0.28 [0.25 – 0.32] year increase in age at diagnosis for children, and a 0.44 [0.38 – 0.51] year increase in age at diagnosis for siblings. For individuals with multiple relatives, each one-year increase in youngest proband age at diagnosis corresponded with a 0.23 [0.11 – 0.35] year increase in age at diagnosis.

**Figure 2:**
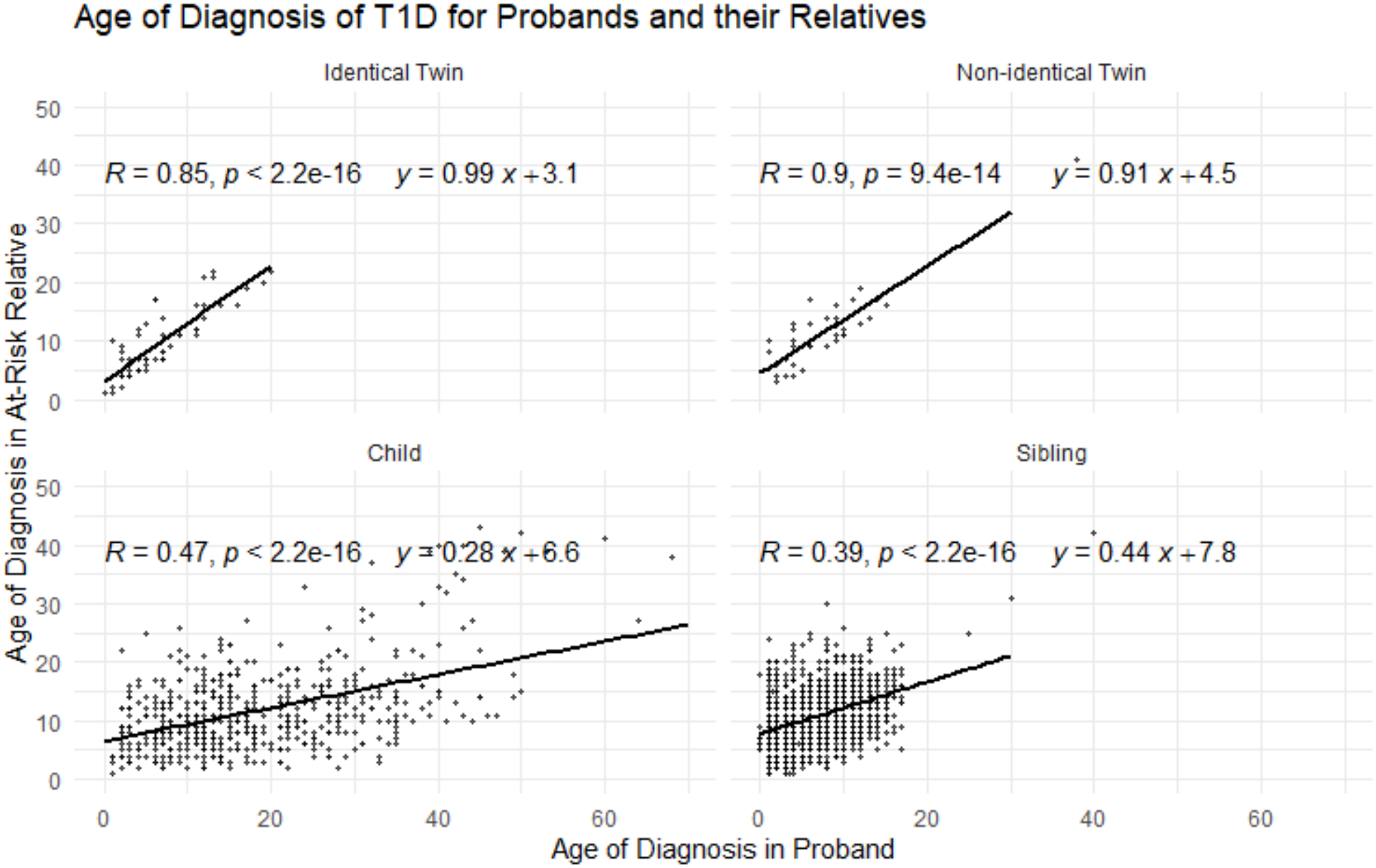
Ages of diagnosis of type 1 diabetes for probands and screened relatives who subsequently developed type 1 diabetes. Pearson R and linear regression line with slope and intercept are included.

### Hazard ratio estimates

Cox regression modeling showed that compared to probands diagnosed by age 5, siblings had a lower hazard ratio (HR) for diagnosis of type 1 diabetes when their proband was diagnosed between age 6 and 10 (HR = 0.75, p < 0.001), between age 11 and 18 (HR = 0.57, p < 0.001), or after age 18 (HR = 0.097, p < 0.001). Compared to probands diagnosed by age 5, children had a lower hazard ratio when their proband parent was diagnosed after age 18 (HR = 0.46, p < 0.001), but did not show statistically significant difference compared to probands diagnosed between ages 6 and 10 (HR 0.82, p = 0.17) or between ages 11 and 18 (HR = 0.87, p = 0.30). Compared to probands diagnosed by age 5, identical twins had a lower hazard ratio when their proband was diagnosed between age 6 and 10 (HR = 0.43, p = 0.004) and between ages 11 and 18 (HR = 0.38, p = 0.003) but did not show statistically significant difference compared to probands diagnosed after age 18 (HR = 0.42, p = 0.23). Non-identical twins did not show any statistically significant differences between groups.

## Conclusions

First degree relatives of individuals with type 1 diabetes are at a higher risk of developing type 1 diabetes themselves [1–4]. However, it is less well described whether individuals have differing risks based on the age their relative was diagnosed with type 1 diabetes. Our logistic regression modeling showed a decreasing risk for identical twins, siblings, and children of individuals to develop type 1 diabetes as their proband relative’s age at diagnosis increased. Calculation of risk ratios showed a significant increase in risk for development of two or more antibodies, for development of type 1 diabetes, and for development of type 1 diabetes by age 10 for siblings of probands diagnosed by 5 years of age compared to probands diagnosed at 6 to 10 years, 11 to 18 years, or greater than 18 years. However, we only saw a significant increase in risk for children of both mothers and fathers with type 1 diabetes when the proband was diagnosed by 5 years of age compared to probands diagnosed at greater than 18 years.

Identifying individuals with the highest risk of developing positive antibodies and type 1 diabetes offers several benefits. Identification of autoantibody-positive children can lead to a more timely diabetes diagnosis, which is associated with a decreased risk of DKA and fewer complications at diagnosis [15]. Identification of high-risk individuals is also important, as therapies that delay or prevent type 1 diabetes can be used in those with islet autoimmunity. As an example, currently teplizumab, an anti-CD3 monoclonal antibody, has been shown to delay progression from stage 2 type 1 diabetes to stage 3 type 1 diabetes by a median of 24 months [16, 17].

Currently, first-degree relatives are eligible to be screened by TrialNet if they are between the ages of 2 and 45 years old [14]. However, TrialNet’s protocol does not offer guidance within this range for when individuals should be screened [14]. Utilization of the age of diagnosis in the proband offers a potentially personalized approach for determining when to screen first degree relatives. Like previous studies, we found strong correlations between ages of diagnoses for twins who subsequently develop type 1 diabetes [5, 6]. However, we also found a modest, yet still significant, correlation in the age at diagnosis between probands and their siblings or children who subsequently developed type 1 diabetes. With 562 parent-child pairs and 1329 sibling pairs both developing type 1 diabetes within this study, this offered a significantly larger sample size than previous studies [9, 11]. Hence, an individual’s age at type 1 diabetes diagnosis can guide not only who may be at higher risk for developing type 1 diabetes but also offer potential insight as to when their relatives may be at highest risk for developing type 1 diabetes.

A strength of this analysis was its large sample size, with over 125,000 individuals with first-degree relatives with type 1 diabetes included for investigation. Another strength was long-term follow-up, with individuals being followed for up to 20 years. Individuals had extensive antibody testing completed, allowing for analysis of risk for developing autoantibodies.

There were several limitations to this study. First, many individuals were only screened once for development of islet autoimmunity, meaning that individuals who subsequently developed islet autoantibodies or type 1 diabetes could have been missed. However, as described above, there was significant long-term reporting even among individuals no longer being actively screened with TrialNet. Second, this data set did not include whether screened individuals shared the same proband relative. This limited our ability to complete mixed-effects modeling, as we could not include familial association as a random effect. Third, proband history was self-reported, risking errors for exact age of relative at diagnosis, as well as possible omission of additional family members with type 1 diabetes.

Further research on this topic could include investigating possible shared genetic or environmental effects leading to the higher risk for individuals with first-degree relatives diagnosed at a younger age. TrialNet collected a limited number of data regarding possible shared factors, including HLA typing, which may offer a genetic explain age-of-onset correlations and risk among relatives. Analyses of longitudinal type 1 diabetes risk studies on birth cohorts could be useful in eliciting any environmental effects that are leading to these findings.

In conclusion, we found that within the TrialNet population, first-degree relatives of individuals diagnosed with type 1 diabetes at a younger age have an increased risk of developing type 1 diabetes. Our pooled risk analysis found siblings of individuals diagnosed by age 5 to be at higher risk for development of two or more positive antibodies, development of type 1 diabetes, or development of type 1 diabetes compared to siblings diagnosed at older age groups. However, for parent-child pairs, we only found an increased risk of these outcomes for parents diagnosed by age 5 compared to parents diagnosed after age 18. Additionally, we found a modest, yet significant correlation between ages at diagnosis for both siblings and parent-child pairs. Understanding the increased risk for first-degree relatives of individuals diagnosed with type 1 diabetes at a young age has potential implications for family screening, research study design, and risk counseling.

## Data Availability

All data produced in the present study are available upon reasonable request to the authors. Data from TrialNet studies is available directly through the NIDDK data-repository website.

## Acknowledgments

The authors thank the Type 1 Diabetes TrialNet Study Group for allowing us to analyze their data and for providing support to this project.

## Author Contributions

G.L.P. performed the statistical analysis, contributed to study concepts and design, and drafted and revised the manuscript. M.J.T., C.T.P, and A.W.N. contributed to study concept and design, contributed to discussion, and reviewed and edited the manuscript. J.B.L. provided statistical support and reviewed the manuscript.

## Prior Presentation

Portions of this work were presented as an abstract and oral presentation at the Pediatric Endocrine Society Annual Meeting in San Francisco, CA, April 30 – May 3, 2026. Portions of this work were presented as an abstract and poster presentation at the American Diabetes Associations Scientific Sessions in New Orleans, CA, June 5 – June 8, 2026.

